# Facilitating access to clinical skills practice kits improves medical student confidence in clinical skills

**DOI:** 10.64898/2026.12.09.26369956

**Authors:** Marie McIlroy, Joanna Zawadzka, Máirtín Ó Maoláin, Emer O’Brien

## Abstract

**Introduction:** First-year undergraduate medical students at the Royal College of Surgeons in Ireland consistently requested additional opportunities to practise clinical skills (CS), outside of structured CS teaching sessions. In response, CS kits containing the required equipment (e.g., stethoscopes, tendon hammers) were made available for loan through the library. In addition, student leaders were trained and supported to organise optional, peer-led, self-directed CS practice sessions. This study examined the impact of self-directed CS practice on students’ perceived confidence and competence in CS, performance in the summative OSCE, and the experiences of students facilitating the sessions.

**Methods:** A convergent parallel mixed-methods study informed by self-regulation theory. A cross-sectional survey explored student engagement with CS kits, perceived confidence and competence in CS along with CS assessment results. A focus group with student facilitators further explored the benefits and challenges of organising the sessions. Findings were integrated at the interpretive level.

**Results:** The response rate of the survey was 25% (n=90). 59% of respondents reported using the kits at least once. Repeated users reported significantly higher perceived competence (p=0.0068) and confidence (p=0.0002) than non-users, with a large effect size observed for confidence. A moderate correlation (r=0.52) was observed between practice frequency and confidence. Although repeated users demonstrated slightly higher OSCE scores, differences were not statistically significant. The focus group highlighted educational benefits, leadership development and enhanced agency among student facilitators, alongside opportunities to improve both the implementation and sustainability of the CS kits initiative.

**Conclusion:** Self-directed, peer-led repeated CS practice enhanced students’ perceived competence and confidence, although effects on objective performance outcomes (OSCE) remained inconclusive. Facilitating sessions provided additional educational and leadership benefits, while developing agency. CS kits emerged as a potentially scalable approach to early CS development, however formalising peer-tutor roles, expanding equipment availability, and curriculum integration are recommended to ensure sustainability and equity.

## Introduction

For most medical students, early exposure to clinical skills (CS) occurs in practical sessions focused on specific competencies. However, pressures such as limited availability of clinical teachers - a costly and finite resource (1) - and growing student numbers (2) highlight the need for additional learning opportunities. Peer-assisted learning (PAL) has emerged as an effective approach in CS education (3), offering opportunities for observation, deliberate practice, and feedback in a supportive, low stakes- environment. (4) By enhancing cognitive, affective, and psychomotor development, it also has an impact on learners’ self-efficacy (5) and promotes self-regulated learning.

Early years CS teaching in the Royal College of Surgeons in Ireland (RCSI) is delivered by general practitioners and nurse educators, supplemented by CS videos that enhance learning (6). Despite these supports, students consistently request more opportunities for practice. In response, faculty introduced CS ‘kits’, containing essential equipment (such as stethoscope, tendon hammer, tuning fork, pen torch, sphygmomanometer, tympanic thermometer) and provided video resources demonstrating the use of the equipment for each skill. The kits were available to loan through the library to facilitate self-directed, peer-assisted, reiterative practice. In addition to individual students borrowing the kits, student volunteers, typically in leadership roles within the class were trained by faculty on using the kitsand organised peer-led CS practice sessions, in small groups where participation was voluntary.

To evaluate the impact of this intervention a research study has been conducted. The study incorporates elements of self-regulation theory, which emphasizes learners’ capacity to take an active role in managing their behaviour and influencing their learning context (7, 8). Participation in voluntary peer-led tutorials enables students to develop enhanced agency in their learning. Progression from confidence to competence is iterative (9). Novices typically advance from unconscious incompetence to conscious competence (10), a shift facilitated by repeated, structured practice (11).

The aim of the study was to determine if providing first year medical students opportunities for self-directed, peer-assisted CS practice enhances the perceived confidence and competence in clinical skills. Specifically, the study compared self-reported confidence and competence in CS between students who engaged in self-directed, peer-assisted CS practice and those who did not. The performance in the final Objective Structured Clinical Examination (OSCE), as an objective measure of competence, was also compared between the two groups. Additionally, the experience of students facilitating the sessions, the perceived benefits, challenges, and issues surrounding equitable access to CS equipment were also explored. The study hypothesized that those engaged in repeated, peer-assisted practice demonstrate a greater confidence and self-perceived competence in the skills and might also achieve a higher OSCE score.

## Materials and Methods

### Study design

This was a convergent parallel mixed methods study, collecting complimentary data on the same topic (12). The survey focused on student engagement with the clinical skills equipment and their perceived confidence and competence in clinical skills, whereas the focus groups expanded on the survey topics and explored the challenges for student facilitators organising these self-directed sessions. Both were conducted and analysed separately, and the findings were integrated at the interpretive level (12). The study was reported according to the Strengthening the Reporting of Observational Studies in Epidemiology (STROBE) guidelines (13) and Consolidated criteria for Reporting Qualitative research (COREQ) guidelines (14). Ethics approval was granted from the Royal College of Surgeons in Ireland Research Ethics Committee (February 2025).

### Survey setting, design and analysis

The survey participants were first year undergraduate medical students (n=356). A pilot survey was completed (n=12) seeking feedback on ease of completion, clarity and omissions. A cross-sectional, quantitative, online survey instrument was then administered to the full cohort during a revision teaching session (8th May 2025) via a neutral gatekeeper (Quality Enhancement Office). Prior to this session students were sent the Participant Information Leaflet (PIL) and consent forms via email. A reminder email was sent to students at one and two weeks after the initial survey was circulated. The survey contained 16 questions on the use of clinical skills kits. Questions were tailored depending on the level of usage and experience with the kits. In addition, participants’ perceived competence and confidence in their clinical skills were assessed using a 5-point Likert scale. Explicit consent was obtained to access students’ OSCE assessment results in a pseudonymised format via the neutral gatekeeper and these results were linked to survey responses. Survey data were analysed using R Studio. Data preparation included identifying missing data and excluding them from the analysis on a question-by-question basis. Distributions of survey questions (histograms) were inspected and assumptions for parametric testing checked (using the Shapiro test). Non-parametric tests such as Wilcoxon rank sum test and Kruskal-Wallis tests were used in the analysis.

### Focus Groups setting, design and analysis

On completion of the survey the student leaders (n=12) were asked to participate in focus groups. A focus group topic guide was developed and a PIL and consent form sent via email. A provisional target of three focus groups was decided based on the literature that the final number of focus groups depends on the intersection of the research question, methods, participants and researcher’s interpretation of the data (15, 16). As only 5 of the potential 12 student leaders were available to participate in the focus group. One focus group (1 hour duration) was conducted in-person and the transcript recorded using Microsoft teams. The anonymised transcription was viewed for familiarisation by the main researcher (EOB) and then independently coded by two researchers (EOB) and (MM) as part of an inductive thematic analysis (17, 18). Common themes emerged from the data and there were no discrepancies between the two researchers, ensuring triangulation of the data (19).

## Results

### Survey Results Clinical Skills Kits

The survey was administered to 356 students with 90 respondents, representing a response rate of 25%. 77 students (86%) were aware of the kits, 53 students (59%) used the kits at least once (‘users’), while 37 students (41%) did not (‘non-users’). Kit use was grouped into three levels: 37 students (41%) did not practice at all (‘no practice’), 22 students (24%) used the kits once (‘single practice’), and 31 students (34%) used them more than once (‘repeated practice’) (Figure 1A).

**Figure 1.**
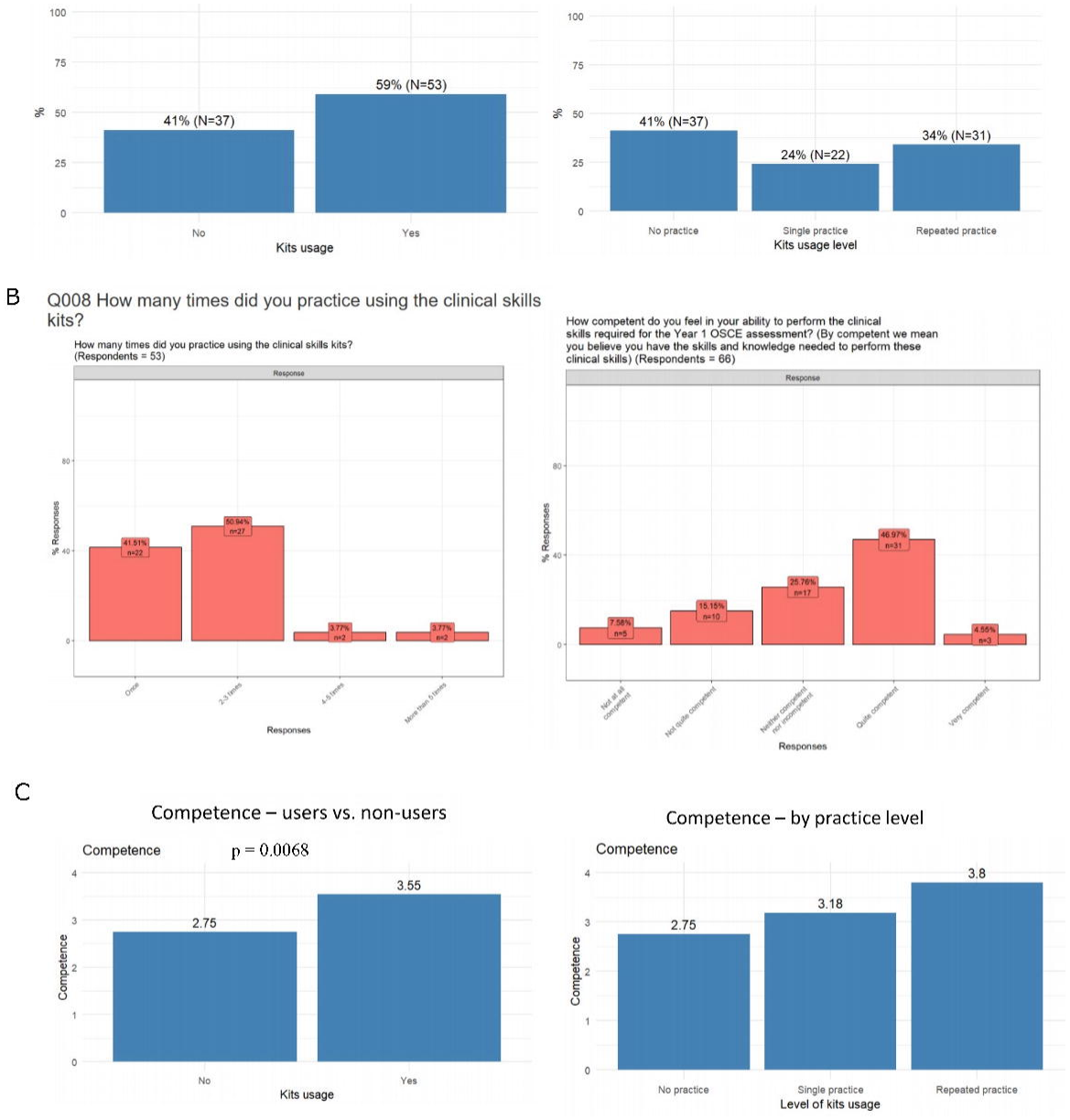
A. A bar chart showing the breakdown of student response to the CS kits usage survey with 59% of students using kits versus 41% that did not. Breakdown of student CS kit usage indicated: no practice (37%), single practice (22%) or repeated practice (34%) (n=90). B.A bar chart provide detailed breakdown of repeated practice (once, 2-3 times, 4-5 times and > 5 times) and students perceived competence in performing CS across these groupings (n=53). C. A bar chart of reported perception of student competence and confidence between users and non-users of CS kits on a 5 points scale (1-5), where 5 indicated the highest level of confidence and competence.

Most of those who practiced with the kit did so either once (42%) or 2-3 times (51%), with only 7% using the kit more than three times (Figure 1B). Improved clinical skills, access to equipment for practice, and opportunities to practise with peers were identified as benefits. Among those who did not use the kits, 45% reported challenges with accessing the kits, indicating insufficient number of kits (‘*They were always loaned out’)* or lack of awareness of the borrowing process from the library. 33% found practice opportunities during tutorials sufficient or had access to clinical skills equipment outside of class. Nearly all non-users (92%) intended to use the kit after the survey was completed and before the OSCE assessment.

Perceived competence and confidence in clinical skills To assess the impact of the kits on the perceived competence and confidence in clinical skills, several comparisons between groups have been performed. Due to the data not meeting the normal distribution criteria and small sample size (less than 30 participants in a group), non-parametric statistical tests were used.

A two-sided Wilcoxon rank sum test was conducted on 68 participants (76% of the total sample, after removing missing or incomplete data) to compare the perceived competence in clinical skills among those who did and did not use the clinical skills kits. There was a significant difference (W = 313.5, p = 0.0068) between the users and non-users with the median rating of competence being greater among those who practiced with the kits (M=4) compared to those who did not (M=3) (Figure 1C). The differences between the three usage groups: ‘No practice’, ‘Single practice’ and ‘Repeated practice’ were tested using the Kruskal-Wallis test. There was an overall significant difference between the three usage groups (H(2) = 11.93, p= 0.003, Effect size: epsilon squared= 0.18), indicating a moderate effect (20) (Figure 1C).

Pairwise comparisons, using Dunn test with p-values adjusted by the Bonferroni method, revealed a significant difference only among those who did not practice compared to those who practiced more than once (Repeated practice) (z = -3.38, p=0.002), suggesting that the perceived competence in clinical skills was the strongest among those who practiced with kits repeatedly.

The analysis of the perceived confidence in clinical skills confirmed similar trends, however the effect on the perceived confidence appears to be stronger. A two-sided Wilcoxon rank sum test was conducted on 68 participants to compare the perceived confidence in clinical skills among those who did and did not use the clinical skills kits. There was a significant difference (W = 239, p = 0.0002) between the users and non-users with the median rating of confidence being greater among those who practiced with the kits (M=4) compared to those who did not (M=3) The Kruskal-Wallis test for three usage groups: ‘No practice’, ‘Single practice’ and ‘Repeated practice’ resulted in a significant difference (H(2) = 20.25, p< 0.001, Effect size: epsilon squared= 0.312), indicating a large effect (20). Pairwise comparisons, using Dunn test with p-values adjusted by the Bonferroni method, revealed a significant difference among those who did not practice compared to those who practiced more than once (Repeated practice) (z = -4.46, p<0.001) and a significant difference between the Single and Repeated practice groups (z = 2.54, p= 0.034). There is a moderate correlation between the number of times practiced and confidence (r=0.52) (Figure 2). These results suggest that the perceived confidence in clinical skills was the strongest among those who practiced with kits repeatedly.

**Figure 2.**
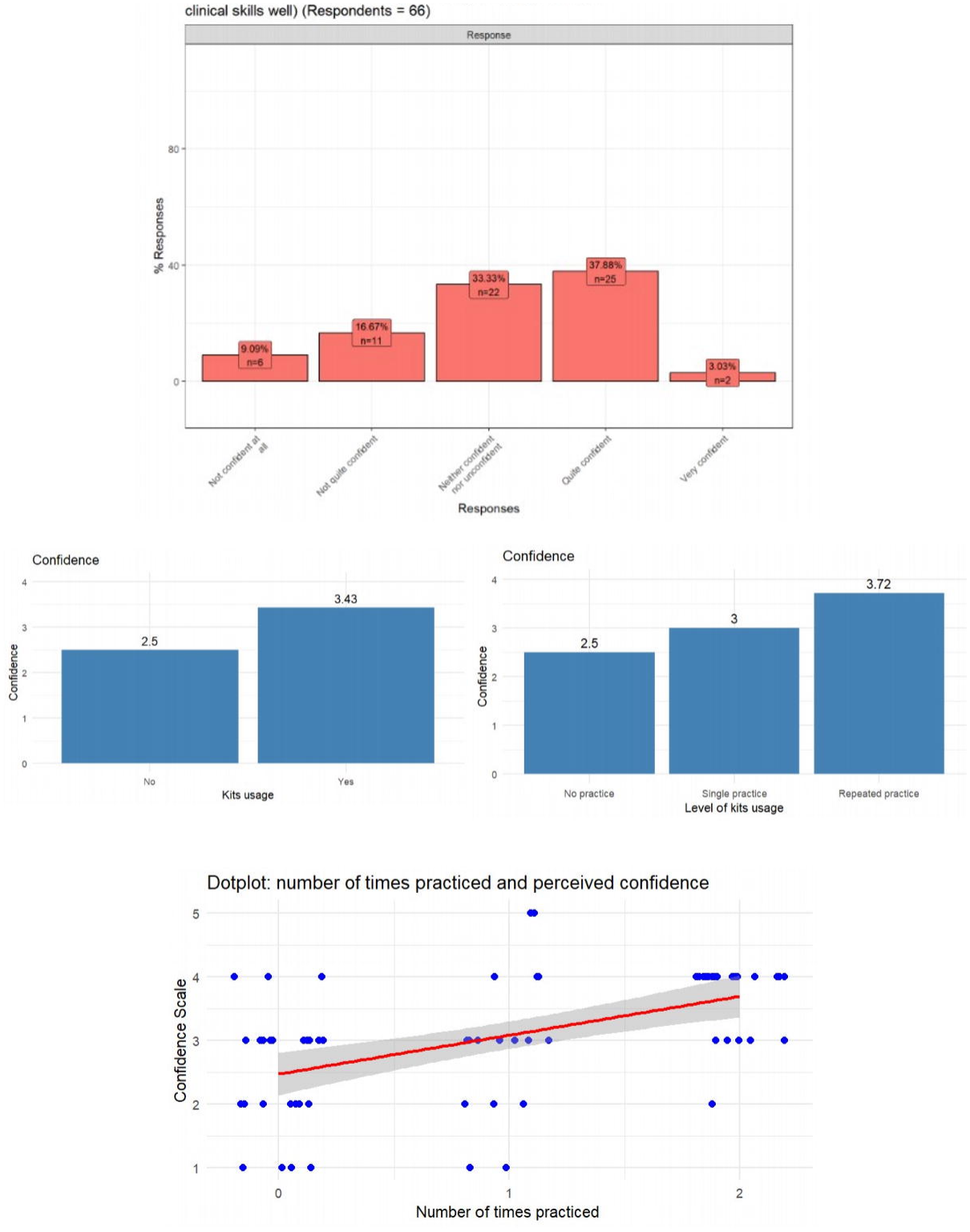
A dot plot showing a linear correlation between the number of practice sessions attended and the self-reported confidence rating

Students also had an opportunity to name the clinical skill they feel most and least confident in (Supplemental Figure 2). Measuring temperature and performing cardiovascular examinations were the skills in which students reported the highest confidence, while applying sterile gloves was a skill students reported lacking confidence. These results indicate a potential to expand the content of the kit to better support practicing the skills students find challenging (e.g. sterile gloves, ECG reading).

### Clinical Skills Assessment results

The Clinical Skills Assessment included 4 stations that evaluated procedural, examination and communication skills and was held 4 weeks after the survey. Assessment data was available for 74 participants (82%), who consented to using their pseudonymised result. Looking at the overall percentage of marks, those who practiced with the kits had a slightly higher mean (88.6) and median (89.2) score for the OSCE assessment compared to those who have not practiced (mean: 86.4, median: 88.4). A Wilcoxon test on median was not significant (W = 598, p = 0.497) (Supplemental Figure 1).

When the three usage groups were considered, those who repeatedly practiced with the kits had the greatest average and median Clinical Skills Assessment score (mean = 89.4, median = 91.07), however the Kruskal Wallis test did not detect an overall effect (H(2) = 1.77, p= 0.41). Spearman’s correlation between the overall Clinical Skills Assessment percentage score and the number of times students practised with the kit was weak (r = 0.13). Similar results were found when station level results were examined. Additional analysis of global ratings that included chi-square statistic to test the association between the three usage groups and Clinical Skills Assessment global ratings. The chi-square test for each station was not significant While there is an indication that students who engaged in repeated practice achieved slightly higher CS Assessment results, a significant difference was not detected.

### Focus Group Results

The focus group analysis revealed five main themes: Process and Logistics, Student Leadership and Agency, Educational Value, Sustainability. (Table 1 contains quotes associated with each theme)

**Table 1.**
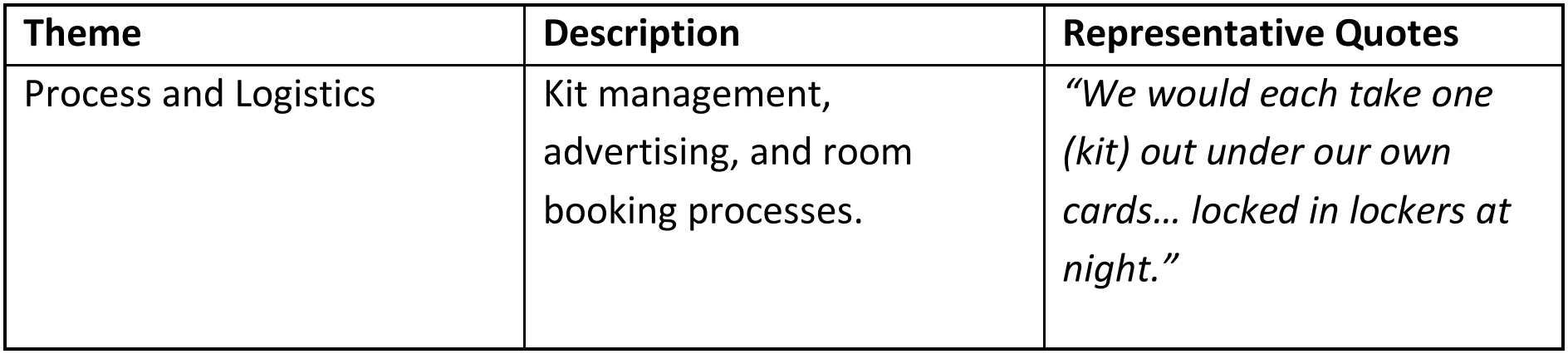
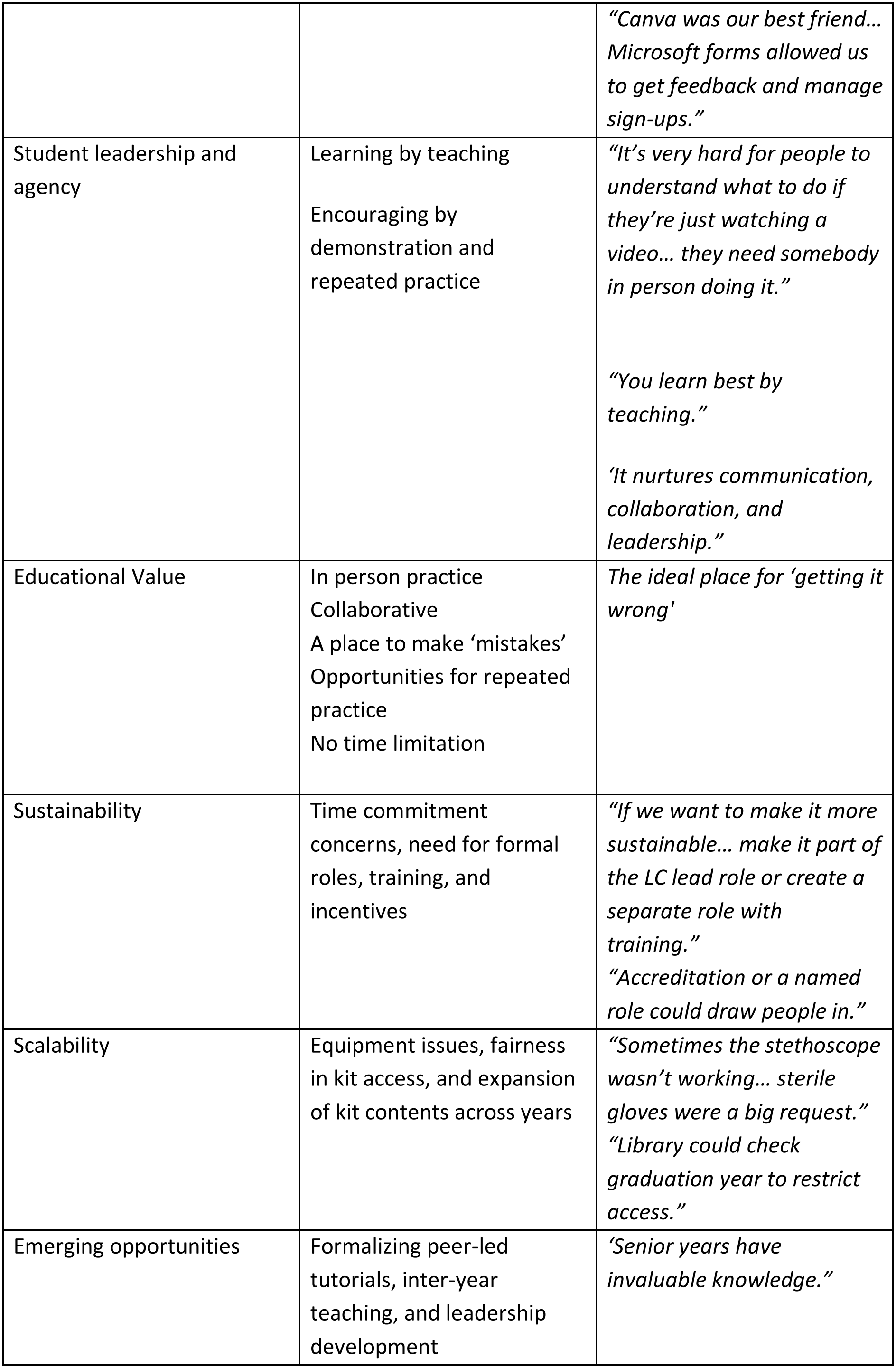
Themes and Representative Quotes from Focus Group Analysis.

| **Theme** | **Description** | **Representative Quotes** |
|---|---|---|
| Process and Logistics | Kit management, advertising, and room booking processes. | *“We would each take one (kit) out under our own cards… locked in lockers at night.”* |
|  |  | *“Canva was our best friend… Microsoft forms allowed us to get feedback and manage sign-ups.”* |
| Student leadership and agency | Learning by teaching<br>Encouraging by demonstration and repeated practice | *“It’s very hard for people to understand what to do if they’re just watching a video… they need somebody in person doing it.”*<br>*“You learn best by teaching.”*<br>*‘It nurtures communication, collaboration, and leadership.”* |
| Educational Value | In person practice<br>Collaborative<br>A place to make ‘mistakes’<br>Opportunities for repeated practice<br>No time limitation | *The ideal place for ‘getting it wrong'* |
| Sustainability | Time commitment concerns, need for formal roles, training, and incentives | *“If we want to make it more sustainable… make it part of the LC lead role or create a separate role with training.”*<br>*“Accreditation or a named role could draw people in.”* |
| Scalability | Equipment issues, fairness in kit access, and expansion of kit contents across years | *“Sometimes the stethoscope wasn’t working… sterile gloves were a big request.”*<br>*“Library could check graduation year to restrict access.”* |
| Emerging opportunities | Formalizing peer-led tutorials, inter-year teaching, and leadership development | *‘Senior years have invaluable knowledge.”* |

### Process and Logistics

The student leaders took charge of kit management and room bookings with assistance from library staff. In addition, advertising the practice sessions was completed using student WhatsApp groups, Canva posters and Microsoft forms. All participants commented on the time commitment required, collaboration and communication needed.

### Student leadership and agency

All student leaders agreed that by having to teach the skills required of year 1 medical students meant that their confidence in their ability to perform these skills improved, as one participant put it: *“You learn best by teaching*.*”*. They also all agreed that they developed leadership skills and encouraged the same of their peers during the peer-led sessions. Having the ability to make their own decisions about attending and practicing meant they took more responsibility for their learning and repeated the skills on more than one occasion that they knew they had not quite mastered.

### Educational Value

The importance of in-person demonstration and practice over video-only learning was highlighted especially in small groups of peers, most participants agreed that this was less intimidating than the structured tutorials with faculty and allowed for *‘getting it wrong’* and having the opportunity to keep trying until they felt confident. Practicing using the blood pressure cuff without the pressure of time was used repeatedly as an example of being able to improve on a procedure that previously students found challenging.

### Sustainability

Most student leaders found that setting up and co-ordinating the sessions was challenging especially with competing time pressures of study and assessment. However, the benefit of learning a skill to a standard that they felt confident to demonstrate that skill helped them improve their own confidence relating to clinical skills assessments *“We had to know what we were doing well enough to teach other people… you learn best by teaching*.*”*. To continue providing the structured sessions for repeated practice the student leads suggested a formalised role for peer tutors, specific training to ensure standardisation between students and offering further incentives to other students to become involved, e.g. certification and/or community hours. Concerns about teaching accuracy highlighted the need for standardisation and quality assurance to ensure correct technique, *“If we were promoting ourselves as teachers, we’d need a course to ensure correct content*.*”*

### Scalability

Most participants suggested that there is a need for additional equipment in the kits (sterile gloves, inhaler devices, peak flow meters etc) and there was a suggestion to expand the kits to include electrocardiogram (ECG) practice.

### Emerging Opportunities

Most participants agreed that formalizing peer-led tutorials and extending to inter-year teaching would improve the visibility and access across years. Some participants suggested the potential for accreditation and development of specific student roles across the institution to promote student voices at the centre of their medical education.

Operational barriers identified, included limited kit availability, uncertainty around borrowing procedures and the time burden placed on student leaders. Solutions emphasised the need for more equipment, regular kit maintenance, standardised training for peer tutors, and formalising and incentivising this role to ensure sustainability and scalability.

### Study Limitations

The survey was representative of students in a medical curriculum, however the small participant number may have made it difficult to detect a significant difference in outcomes. In addition, there was a three-week period between completing the survey and the Clinical Skills assessment, it is possible that some participants who declared not using the kit in the survey, had an opportunity to use it before the Clinical Skills assessment, which may have had a confounding effect on the results.

## Discussion

The study demonstrated that peer-assisted practice sessions with CS kits provided meaningful educational benefits for first year medical students, particularly when students engaged in multiple sessions. Self-directed and the unstructured format of the sessions required a level of autonomy, giving the learner a freedom when, where and how many times to practice, but required a greater effort, organisation and leadership skills. Peer-learning benefits

The uptake of the intervention, with nearly six in 10 students participating in at least one session highlighted an interest among students to engage in additional, peer-assisted practice opportunities. Participation in voluntary peer-assisted sessions may be viewed as a form of self-regulated learning, as students deliberately seek peer support and learning resources to enhance their skills and ties with previous findings on PAL (21).

PAL emerged as a valuable component of this initiative for student leaders, who reported that teaching peers reinforced their own competence, consistent with the “see one, do one, teach one” principle and literature on the benefits of PAL for both tutors and learners (4, 5). Beyond technical skills, student facilitators developed leadership, communication, and organizational abilities, highlighting the broader professional development potential of peer-led models. Student leaders gained enhanced mentorship qualities, communication and teaching skills, underscoring the broader developmental value of PAL.

### Repetition has more impact

One third of respondents engaging in repeated practice (participating in more than one session), repeat users reported significantly higher perceived competence and confidence. As reported by focus group participants, hands-on, peer supported practice in small groups helped students feel comfortable, with opportunities for repeated attempts, strengthening their mastery of more challenging procedures such as blood pressure measurement. Kolb’s experiential learning cycle emphasizes concrete experience, reflection, conceptualisation, and active experimentation as being essential for skill acquisition (22). This aligns closely with self-regulated learning theory, which emphasises learners’ active role in planning, monitoring, and evaluating their learning. In this study, students reported that in-person demonstration and hands-on practice were critical for understanding and mastering CS, which also supports previous evidence that active, experiential strategies improve engagement and skill retention (23, 24). Structured peer-led sessions focusing on specific skills, such as blood pressure measurement, were particularly valued, echoing findings that short, focused, and spaced practice sessions enhance performance (11, 25).

### Learner agency

Another key strength of this initiative was the autonomy it afforded students over their learning. Providing access to CS kits and optional practice sessions represents a significant departure from traditional didactic methods, granting learners greater control over when, how, and with whom they practice. This agency is central to fostering intrinsic motivation and developing habits of lifelong learning, both of which are critical attributes for adult learners and future clinicians (26). Agency in education encompasses the autonomy and influence students have over their learning and their power to take ownership of their educational experiences, which enhances engagement, self-efficacy, adaptability, and intrinsic motivation (27), while fostering self-regulation(28). These qualities underpin knowledge construction, skill development, and personal growth, all essential for healthcare professionals. However, entrenched cultural norms and educator-centred practices often constrain student agency, limiting opportunities for learners to cultivate these skills (27). Initiatives such as self-directed practice and peer-led sessions disrupt these norms by redistributing power and creating environments where students can exercise meaningful choice, thereby preparing them as self-regulated, lifelong learners capable of navigating complex healthcare settings (29). This growing autonomy requires active engagement and effort from those leading the sessions, creating a need to incentivise peer leaders to sustain motivation and attract more students to the role.

### Implications for future education practice

Future initiatives could explore scaling across all medical years and other healthcare disciplines, incorporating inter-year peer teaching, interprofessional learning (IPL) and mentorship models. Evaluating the long-term impact on clinical skills acquisition by reviewing Clinical Skills Assessment performance and clinical readiness will be essential to determine tangible impacts on student learning. Additionally, integrating this approach into formal curricula and timetabling could enhance accessibility and sustainability.

Suggested implications for practice for those considering supporting peer-led initiatives:

- Provision of equipment for practice should reflect the size of the group to support equitable access and fair usage. Consideration must also be given to sustainability and the practical aspects of maintaining and replacing equipment. A pilot phase may be useful, with the initiative scaled up if successful.
- Peer-led repeated practice has a greater impact on confidence in clinical skills. Opportunities for peer-led practice should therefore be signposted clearly and, where possible, aligned with formal teaching sessions to support repeated engagement.
- Peer tutors value the educational opportunity and the autonomy to take control of their own learning. Providing training and support during the early stages of a peer-led programme can enhance engagement and equip peer tutors with the skills needed to run tutorials independently of faculty.
- Formalising the role of peer tutor can support continuity and sustainability of the programme, while also providing recognition and incentives that may increase motivation and attract others to the role.

## Data Availability

All data produced in the present work are contained in the manuscript

## Ethical approval

Ethical approval (RCSI_REC_202411030) was granted by the research ethics committee of the Royal College of Surgeons, Ireland in February 2025

## Acknowledgments

The authors gratefully acknowledge the time provided by the RCSI Year 1 medical student leaders and the full Year 1 cohort.

## Figure Legends

Supplemental

Supplemental_Figure 1:

Box-plots showing IQR of student OSCE results based on usage of CS kits and also by practice level (no practice, single practice and repeated practice).

Supplemental _Figure 2:

Breakdown of skills students reported feeling most and least confident in (n=90)

## References

1. McGrath D, Crowley L, Rao S, Toomey M, Hannigan A, Murphy L, et al. Outcomes of Irish graduate entry medical student engagement with self-directed learning of clinical skills. BMC Med Educ. 2015;15:21.

2. Bonaminio GA, Leapman SB, Norcini JJ, Patel RM, Elnicki DM. The Educational Realities of Increasing Medical School Class Size*. Academic Medicine. 2008;83(10).

3. Niaz HF, Mistry JR. Twelve tips for being an effective clinical skills peer teacher. Med Teach. 2021;43(9):1019–24.

4. Benè KL, Bergus G. When learners become teachers: a review of peer teaching in medical student education. Fam Med. 2014;46(10):783–7.

5. Williams CA, Vidal T, Carletti P, Rizvi A, Tolchinsky CA. Peer-Assisted Learning (PAL): Perceptions and Wellness of First-Year Medical Students. Med Sci Educ. 2021;31(6):1911–8.

6. Jang HW, Kim KJ. Use of online clinical videos for clinical skills training for medical students: benefits and challenges. BMC Med Educ. 2014;14:56.

7. Bandura A. Human agency in social cognitive theory. 1989;44(9)(1175–1184).

8. Sandars J CT. Self-regulation theory: applications to medical education: AMEE Guide No. 58. 2011;2011; 33(11)(875–86).

9. O’Donoghue D, Davison G, Hanna LJ, McNaughten B, Stevenson M, Thompson A. Calibration of confidence and assessed clinical skills competence in undergraduate paediatric OSCE scenarios: a mixed methods study. BMC Med Educ. 2018;18(1):211.

10. Burgess A, van Diggele C, Roberts C, Mellis C. Tips for teaching procedural skills. BMC Med Educ. 2020;20(Suppl 2):458.

11. Nicholls D, Sweet L, Muller A, Hyett J. Teaching psychomotor skills in the twenty-first century: Revisiting and reviewing instructional approaches through the lens of contemporary literature. Med Teach. 2016;38(10):1056–63.

12. Fetters MD, Curry LA, Creswell JW. Achieving integration in mixed methods designs-principles and practices. Health Serv Res. 2013;48(6 Pt 2):2134–56.

13. von Elm E, Altman DG, Egger M, Pocock SJ, Gøtzsche PC, Vandenbroucke JP. The Strengthening the Reporting of Observational Studies in Epidemiology (STROBE) statement: guidelines for reporting observational studies. PLoS Med. 2007;4(10):e296.

14. Tong A, Sainsbury P, Craig J. Consolidated criteria for reporting qualitative research (COREQ): a 32-item checklist for interviews and focus groups. International Journal for Quality in Health Care. 2007;19(6):349–57.

15. Saunders B, Sim J, Kingstone T, Baker S, Waterfield J, Bartlam B, et al. Saturation in qualitative research: exploring its conceptualization and operationalization. Qual Quant. 2018;52(4):1893–907.

16. Braun V, Clarke V. To saturate or not to saturate? Questioning data saturation as a useful concept for thematic analysis and sample-size rationales. Qualitative Research in Sport, Exercise and Health. 2021;13(2):201–16.

17. Weyant E. Research Design: Qualitative, Quantitative, and Mixed Methods Approaches, 5th Edition. Journal of Electronic Resources in Medical Libraries. 2022;19(1-2):54–5.

18. Braun V, Clarke V. Toward good practice in thematic analysis: Avoiding common problems and be(com)ing a knowing researcher. International Journal of Transgender Health. 2023;24(1):1–6.

19. Carter N, Bryant-Lukosius D, DiCenso A, Blythe J, Neville AJ. The use of triangulation in qualitative research. Oncol Nurs Forum. 2014;41(5):545–7.

20. Martin EL, Martinez DA. The effect size in scientific publication. Educación XX1. 2023;26(1):9–17.

21. Zheng B ZY. Self-regulated learning: the effect on medical student learning outcomes in a flipped classroom environment. 2020;Mar 31;20(1):100.

22. Kolb D. Experiential Learning: Experience As The Source Of Learning And Development1984.

23. Tamachi S, Giles JA, Dornan T, Hill EJR. “You understand that whole big situation they’re in”: interpretative phenomenological analysis of peer-assisted learning. BMC Med Educ. 2018;18(1):197.

24. Maia D, Andrade R, Afonso J, Costa P, Valente C, Espregueira-Mendes J. Academic Performance and Perceptions of Undergraduate Medical Students in Case-Based Learning Compared to Other Teaching Strategies: A Systematic Review with Meta-Analysis. Education Sciences. 2023;13(3):238.

25. Kleim JA, Hogg TM, VandenBerg PM, Cooper NR, Bruneau R, Remple M. Cortical synaptogenesis and motor map reorganization occur during late, but not early, phase of motor skill learning. J Neurosci. 2004;24(3):628–33.

26. McCoy L, Pettit RK, Kellar C, Morgan C. Tracking Active Learning in the Medical School Curriculum: A Learning-Centered Approach. J Med Educ Curric Dev. 2018;5:2382120518765135.

27. Jamieson J, Torre D. Twelve tips to afford students agency in programmatic assessment. Med Teach. 2025;47(7):1103–11.

28. Zimmerman BJ. Becoming a Self-Regulated Learner: An Overview. 2002;41(2),.

29. Morris TH, Bremner N, Sakata N. Self-directed learning and student-centred learning: a conceptual comparison. Pedagogy, Culture & Society. 2025;33(3):847–66.

