## Supplementary figures and images for "Facilitating access to clinical skills practice kits improves medical student confidence in clinical skills"

### Supplemental Figure 1

#### Supplemental Figure 1

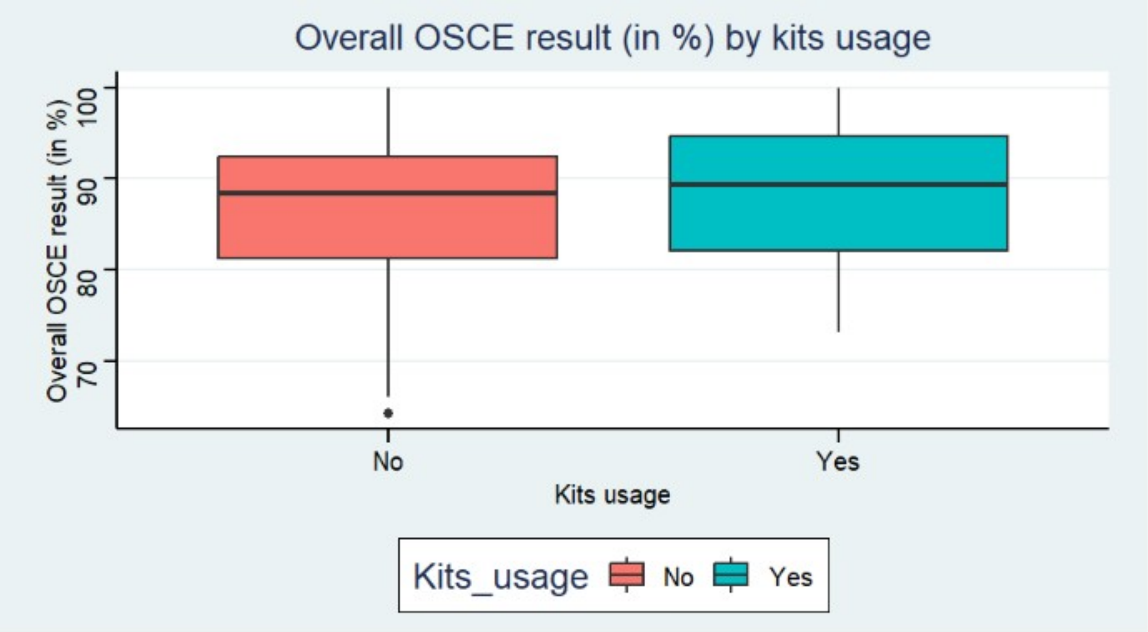



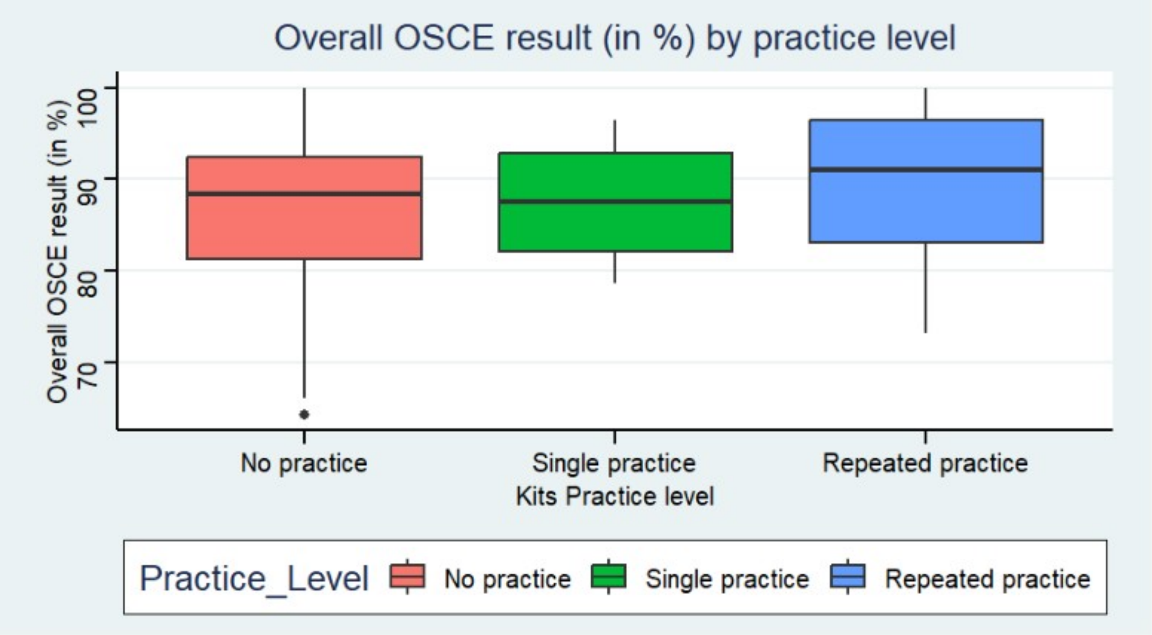

### Supplemental Figure 2

#### Supplemental Figure 2

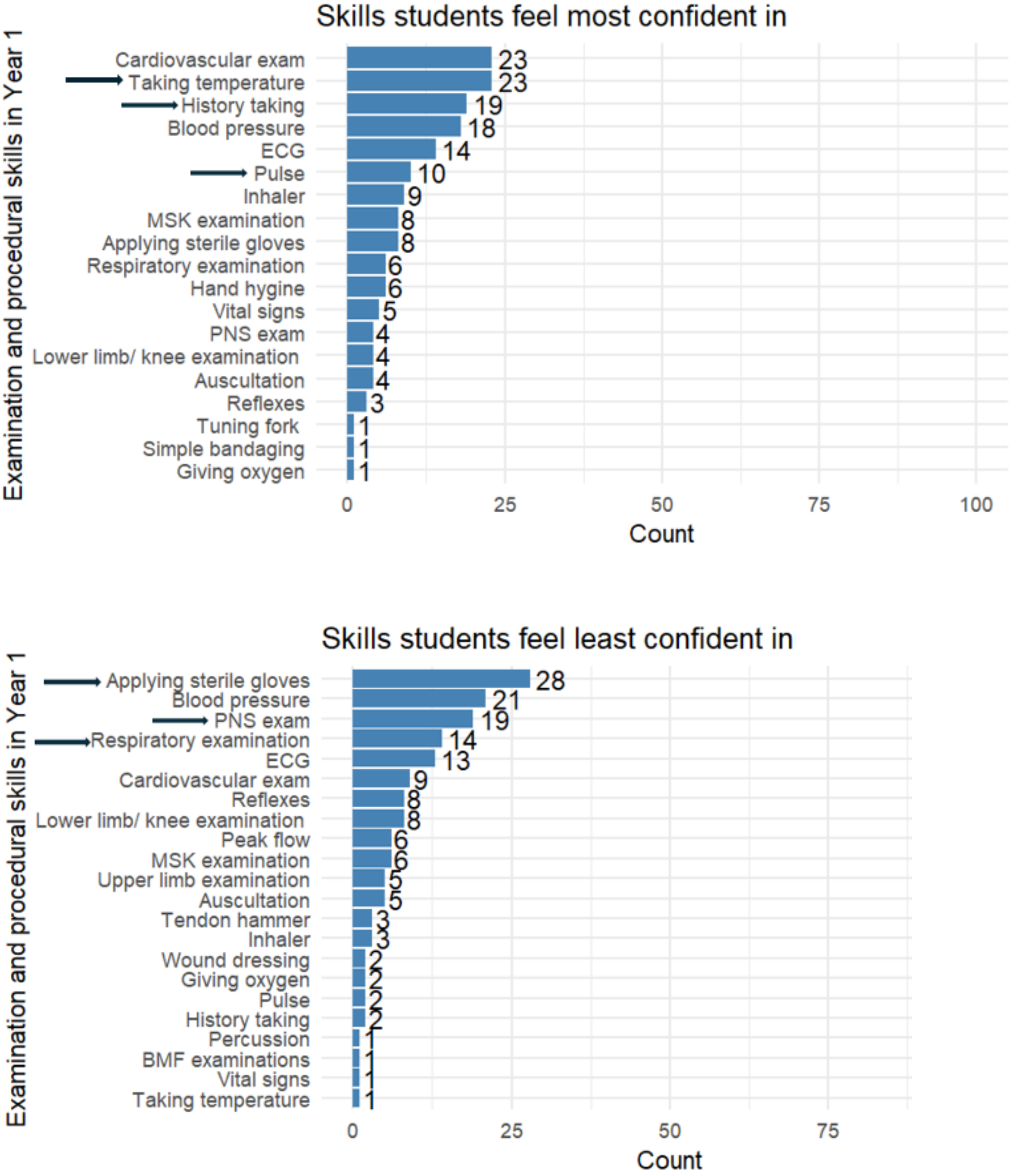
